# Maintaining HIV control in an era of severe funding uncertainty: multi-model cost-effectiveness analyses of HIV treatment and prevention scenarios in eight sub-Saharan African countries

**DOI:** 10.64898/2026.12.08.26369933

**Authors:** Maria Nadia Carvalho, Joseph Corlis, Meghan Reidy, Robert Glaubius, Rachel Esra, Rowan Martin-Hughes, Anna L Bowring, Debra ten Brink, Daniel T Citron, Anna Bershteyn, Mmatlou Kubyana, Jennifer Smith, Loveleen Bansi-Matharu, Tara D Mangal, Jacco Thijssen, Mark Freeman, Michael Pickles, Andrew N Phillips, Dobromir Dimitrov, Edinah Mudimu, Katharine Kripke, Paul Revill

## Abstract

**Background:** Substantial reductions in international development assistance have ushered in a new phase of the HIV response in sub-Saharan Africa, threatening gains achieved over the past two decades and forcing governments to make difficult resource allocation decisions. This study assesses the cost and health outcomes of maintaining a minimum package of interventions sufficient to sustain epidemic control, defined as HIV incidence in 2073 being at least 10% lower than its 2023 level.

**Methods and findings:** We used six HIV epidemic models across eight sub-Saharan African countries and one subnational setting to identify a minimum intervention package capable of achieving HIV control by incrementally adding cost-effective and cost-saving interventions to a base scenario in which most prevention, adherence support, and some testing programs were discontinued while treatment availability was maintained. We compared from outcomes from this scenario to a status quo scenario maintaining 2024 intervention levels and to a “worst-case” scenario, which assumed the same intervention levels as the base case with an additional 50% reduction in antiretroviral therapy (ART) coverage.

Across all settings, each model projected that the status quo scenario would avert the greatest number of disability-adjusted life years, with the minimum package, status quo, or both scenarios consistently falling on the efficiency frontier. Differences across models likely reflect variability in assumptions and parameters related to the cost and impact of HIV prevention interventions and the continued availability of ART. The resurgence of HIV projected under the worst-case scenario underscores the importance of maintaining HIV treatment as the first priority, even amid declining international assistance and changes in funding arrangements.

**Conclusions:** Minimum packages of HIV interventions needed to maintain epidemic control can be delivered cost-effectively across diverse settings, although their composition and economic value vary with epidemic, health system, and economic contexts. It is likely that international funding for the lowest income African countries will need to be prioritized to retain HIV control in these settings.

**Author summary:** *Why was this study done?:*

- The abrupt reduction of global health development assistance threatens to reverse decades of progress made by HIV programs worldwide. As national governments face decisions about domestic resource allocation, economic evaluations can inform these decisions by identifying interventions and programs that deliver sufficient health gains relative to their costs to justify investment of limited resources.
- This cost-effectiveness analysis complements a multi-model analysis that sought to identify components of minimum packages required to control HIV—defined as HIV incidence in 2073 projected to be at least 10% lower than its 2023 level. This article presents an economic analysis of the scenarios by comparing the results of multiple models across eight countries to generate country-specific recommendations related to HIV programming and comparisons of model outputs for researchers and policymakers.

*What did the researchers do and find?:*

- We considered four scenarios in six well-established HIV models including: a “base” scenario where all primary HIV prevention programs, ART adherence support and some HIV testing were discontinued while ART provision was kept in place; a “minimum package” scenario of interventions needed to control HIV incidence; a “status quo” scenario where interventions continued as they were in 2024; and a “worst-case” scenario that assumed the same intervention levels as the base case with ART coverage reduced by 50%.
- We calculated incremental cost-effectiveness ratios (ICERs) for each scenario based on disability-adjusted life years (DALYs) averted and the incremental net health benefits (NHBs), and constructed efficiency frontiers for each country and model. We compared ICERs to country-specified cost-effectiveness thresholds to determine whether the DALYs averted in each scenario represented good value for the additional costs within each country’s context. We also compared the modeled projections of HIV incidence trends during the 50-year timeframe to each scenario’s ICER and NHB results. Our analysis suggests that, in most cases, both status quo and minimum package scenarios can achieve declining HIV incidence while remaining broadly economically compatible with national HIV strategies and available health sector resources.

*What do these findings mean?:*

- These findings illustrate that almost all countries can implement a minimum package of services capable of maintaining HIV control.
- Countries will need to balance efficiency, affordability, epidemiological impact, equity, and broader health system priorities when making decisions about HIV investments. The findings also highlight the continued importance of achieving and maintaining HIV control as a priority objective.

## Introduction

After more than 20 years of dedicated international effort, significant reductions in international development assistance (“aid”) for HIV—from bilateral United States investments; country allocations by the Global Fund to Fight AIDS, Tuberculosis and Malaria; and direct foreign aid from other countries—hold potentially drastic implications for HIV prevention and treatment worldwide [1–3]. This has led to efforts to enhance African health sovereignty, in which mandated government officials have more autonomy to decide policy directions [4]. The UNAIDS HIV Prevention 2030 Global Access Framework also documents the need to shift toward country-led and domestically funded HIV programs to ensure continued access to HIV prevention [5]. As national governments focus their efforts on sustainably strengthening health systems and achieving universal health coverage, national policymakers must make decisions regarding the prioritization of domestic resources for the HIV response in relation to other health programs.

Economic evaluation studies can support budget allocation decisions by identifying which interventions and programs offer health gains which are large enough relative to costs to warrant investment of limited resources. There are various forms of economic evaluation, and the prominence of the use of each form reflects the needs of difference phases of the HIV response in sub-Saharan African. Before the full scale-up of antiretroviral therapy and preventative services, return on investment studies demonstrated the value of committing additional budgets towards addressing HIV. The 2011 HIV investment case by Swartlander and others, for instance, supported the strategic direction of UNAIDS and helped facilitate a flow of additional funds towards HIV [6]. As HIV budgets flatlined in the late 2010s, there was a shift in emphasis towards cost-effectiveness analyses and budget impact analyses to guide the allocation of limited resources. The Optima HIV studies, for instance, modeled the health consquences of alternative allocations of a country’s national budget for HIV [7].

Following the global aid cuts of 2025-26, the HIV response has entered an unprecedented phase in which many of the gains achieved by HIV programs worldwide over the past 20 years are at risk of being reversed [8]. Preventing a resurgence in HIV incidence will require a renewed focus on sustaining the most critical components of HIV treatment and prevention programs with emphasis on long term financing from domestic health investments in African countries [9, 10]. Critically, this requires consideration of not only which healthcare interventions are funded but also how the supporting health systems and infrastructure—for instance, supply chain management, human resource planning, and monitoring and evaluation— that were previously supported by international funders for HIV can best be maintained [11].

This requires difficult decisions as national ministries of health and finance must determine how much of their budgets to commit to health at all, and how much of those portions to allocate to HIV programming versus other health services [12,13].

Previous studies have suggested that primary HIV prevention tools must either focus on communities at higher risk of acquiring HIV or become less expensive in order for policymakers to approve their implementation on the basis of cost-effectivenesswith little attention dedicated on epidemic control [14]. Since current modeling and economic analyses are not able to fully capture the long-term consequences of an HIV incidence rebound, we believe that assessments of HIV investments should be framed not only in terms of maximizing disability-adjusted life years (DALYs) averted, but also in terms of preserving existing gains and ensuring that funding reductions do not trigger a resurgence in HIV incidence. This paper complements standard cost-effectiveness analyses by identifying the essential components of a minimum package of interventions needed to preserve existing gains and avoid a resurgence in HIV incidence as funding declines. We build on a coordinated, multi-model exercise in eight sub-Saharan African countries and one subnational setting to identify the essential components of a minimum package of interventions to sustain HIV epidemic control, defined in this exercise as HIV incidence in 2073 at least 10% lower than it was in 2023 (S 1). With this article, we present an economic analysis of the scenarios outlined in the companion modeling paper. By comparing the results of multiple models across eight countries, we generate both country-specific recommendations related to HIV programming as well as comparisons of model outputs that yield novel insights to inform future policies in these eight countries and beyond.

## Methods

### Overview of models

Table 1 lists the HIV epidemic models used and the epidemic settings where they have been applied to identify minimum packages of interventions likely to lead to HIV control.

**Table 1.**
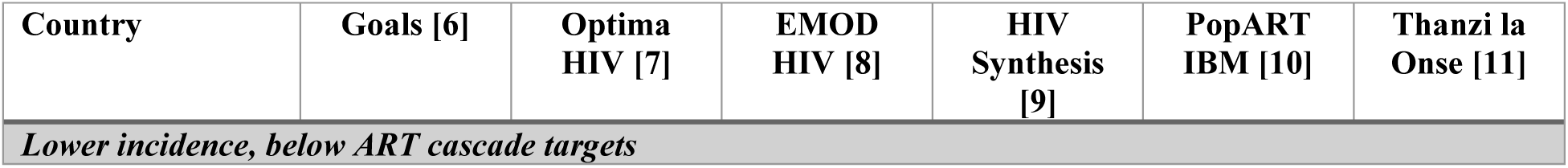
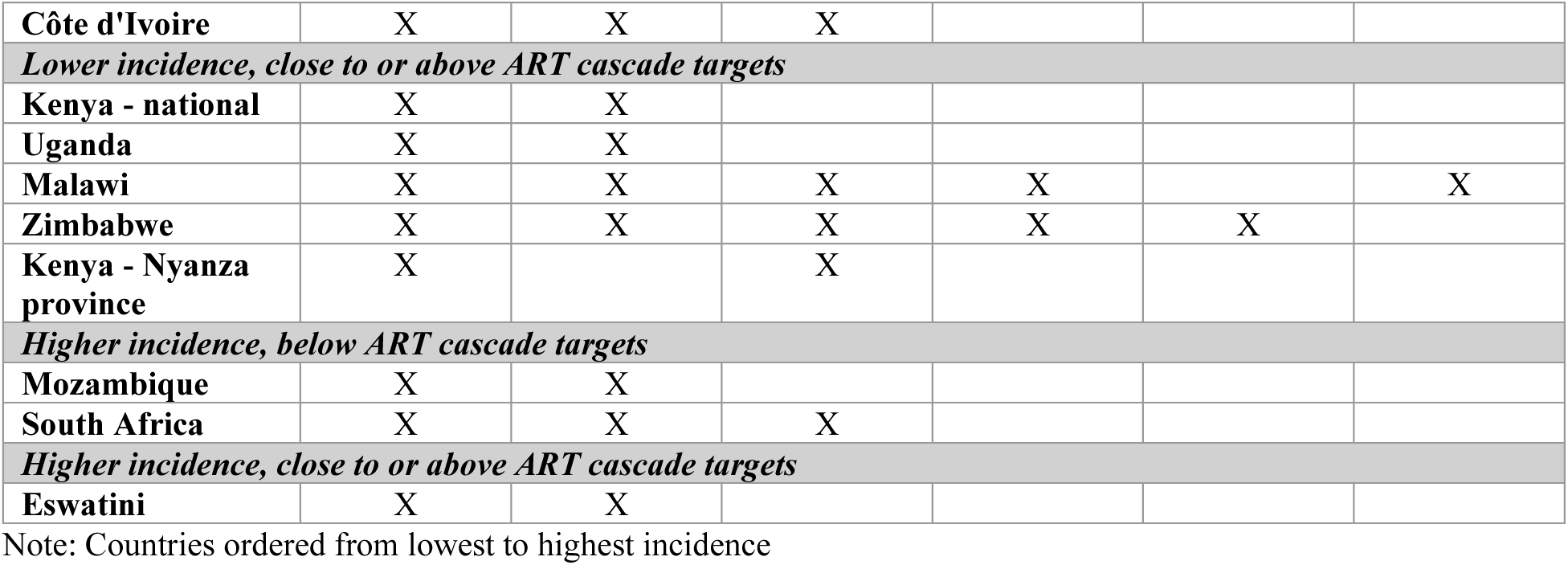
Multi-model exercise countries and models.

| **Country** | **Goals [6]** | **Optima HIV [7]** | **EMOD HIV [8]** | **HIV Synthesis [9]** | **PopART IBM [10]** | **Thanzi la Onse [11]** |
|---|---|---|---|---|---|---|
| ***Lower incidence, below ART cascade targets*** |  |  |  |  |  |  |
| **Côte d'Ivoire** | X | X | X |  |  |  |
| ***Lower incidence, close to or above ART cascade targets*** |  |  |  |  |  |  |
| **Kenya - national** | X | X |  |  |  |  |
| **Uganda** | X | X |  |  |  |  |
| **Malawi** | X | X | X | X |  | X |
| **Zimbabwe** | X | X | X | X | X |  |
| **Kenya - Nyanza province** | X |  | X |  |  |  |
| ***Higher incidence, below ART cascade targets*** |  |  |  |  |  |  |
| **Mozambique** | X | X |  |  |  |  |
| **South Africa** | X | X | X |  |  |  |
| ***Higher incidence, close to or above ART cascade targets*** |  |  |  |  |  |  |
| **Eswatini** | X | X |  |  |  |  |

Note: Countries ordered from lowest to highest incidence

Descriptions of the models and of the minimum packages identified for each country and model are presented in detail in another paper, and are briefly described in S 1. A summary of each model including structure, simulation and calibration methods is available from the HIV Modelling Consortium website (http://hivmodeling.org/). This analysis is reported in accordance with the Consolidated Health Economic Evaluation Reporting Standards (CHEERS) checklist (S 2).

### Scenarios

The four scenarios explored in this exercise are summarized below. Additional details about the interventions included in each scenario and intervention scale up are described in S 3.

### Status quo scenario

This served as the reference scenario in which each model projected forward the HIV program as represented in 2024 for 50 years.

### Base scenario

To represent the disruption to HIV programs that occurred in 2025, in this scenario all HIV prevention interventions, including pre-exposure prophylaxis (PrEP), voluntary male medical circumcision (VMMC), condom distribution, key population outreach, proactive HIV testing for most models, and adherence support were discontinued starting in 2025, while access to antiretroviral therapy (ART) was maintained.

*“Worst-case” scenario*

This scenario builds on the baseline scenario, with an additional 50% reduction in ART coverage starting in 2025, representing further limitations of HIV funding.

### Minimum package scenario

A “minimum package” of interventions necessary to achieve HIV epidemic control was identified for each model and setting. This was accomplished by first simulating the interventions individually by adding them to the base scenario using standardized targets (*S 3. Modeled interventions and scale-up targets*). HIV prevention interventions were ordered and selected for inclusion on the basis of cost-effectiveness compared to the base scenario until incidence in 2073 was at least 10% lower than it had been in 2023. Interventions that were cost-saving (i.e., that reduced total spending and averted DALYs relative to the base scenario) were also included in the final minimum package for each country. In five instances, HIV incidence was already declining in the base scenario and no additional interventions were found to be cost-saving for inclusion in the minimum package scenario, so this scenario was not presented for these model-setting combinations (i.e., in Optima HIV for Cote d’Ivoire, in Optima HIV for Zimbabwe, in EMOD for Zimbabwe, in EMOD for Malawi, in Thansi la Onse for Malawi) [15].

### Intervention unit costs

Modeling teams used standardized unit costs for each setting and for each intervention; these were used to estimate the total cost of each scenario and in each setting over the 50-year timeframe.

### PrEP unit costs

Some models estimated the cost of PrEP based on the annual average cost per person-year, while other estimated the cost of PrEP based on costs per initiation or refill visit. In both cases, costs included the cost of the PrEP product itself as well as service delivery costs. Daily oral and Dapivirine ring PrEP costs were obtained from the USAID Global Health Supply Chain

Program catalog 2023 and augmented by 22% for procurement/freight and handling costs [16]. Unit costs for injectable PrEP (lenacapavir or cabotegravir, depending on the model), a syringe and two needles were obtained from the Viiv non-profit cost for 2024 and the USAID Global Health Supply Chain Program catalog 2023 and augmented by 22% for procurement/freight and handling costs [16]. PrEP service delivery costs by method and country were obtained from PrEP-it (https://www.prepitweb.org/).

### VMMC unit costs

Unit costs for VMMC for each country were calculated by averaging public sector VMMC costs for each country [17]. These were converted to local currency then inflated to 2023 levels in local currency using a gross domestic product deflator, then converted back to USD.

### Other unit costs

Unit costs for outreach were obtained from country-specific sources including national strategic plans, HIV investment cases, and primary costing studies [18–28]. Unit costs for HIV testing were obtained from [29], while unit costs for ART, PMTCT and condoms were obtained from [30] (S 4).

### Cost-effectiveness analysis

We conducted an analysis for each country and model (see Table 1). Each model reported the annual costs and DALYs accrued annually under each scenario for each country as primary outcomes; these were discounted 3% annually to calculate cumulative costs and DALYs accrued over the 50-year timeframe [31]. To calculate incremental cost-effectiveness ratios (ICERs), all scenarios were ranked by their expected costs (least to greatest) for each country and model.

Next, we calculated the number of DALYs averted in the respective countries and models by subtracting the DALYs accrued for each scenario from the scenario which accrued the largest number of DALYs in each model (worst-case scenario in all models). Dominated and extendedly-dominated scenarios (i.e., those with higher costs and lower DALYs than another intervention or linear combination of scenarios) were excluded. Then, we determined the ICER for each scenario, providing the additional cost required to achieve one additional DALY averted for each non-dominated scenario. Using the ICERs for non-dominated scenarios, we constructed efficiency frontiers, a visual representation of the set of scenarios that offer the greatest health gains for any given level of spending, for each country and model to illustrate the additional cost required to achieve additional DALYs averted.

We compared ICERs to each country’s cost-effectiveness threshold (CET), which represents the maximum that a payer is likely able to pay to avert a DALY [6]. This reflects the health opportunity costs associated with the use of a domestic national health budget, in terms of the health gains of foregone interventions that consequentially go unfunded. We obtained CETs from studies that aimed to estimate opportunity costs for countries across the world by examining the relationship between health spending and health outcomes [32,33]. These values were triangulated with national health benefits package analyses for Malawi, Uganda, and Eswatini (see Table 2) [33–35].

**Table 2.** Indicative cost-effectiveness threshold for each country.

| *Country* | *HIV Incidence per 1,000 adults (15-49) in 2023<sup>a</sup>* | *Domestic health expenditure per capita (for general health care) in 2023 (in USD)<sup>b</sup>* | *Cost-effectiveness threshold for general health care expenditure (in USD)<sup>c</sup>* |
|---|---|---|---|
| Côte d’Ivoire | 0.41 [0.23 - 0.74] | 25.80 | 255 |
| Kenya – National | 0.53 [0.32 - 0.83] | 38.15 | 160 |
| Kenya – Nyanza province | 1.2 [0.8 - 2.1] | - | 160 |
| Malawi | 0.92 [0.66 - 1.3] | 5.29 | 80 |
| Uganda | 1.4 [0.99- 2] | 9.86 | 120 |
| Zimbabwe | 1.4 [1.1 – 1.9] | 20.36 | 275 |
| Mozambique | 4.9 [3.8 – 6.1] | 14.01 | 140 |
| South Africa | 5.3 [4.8 – 5.7] | 330.61 | 1,285 |
| Eswatini | 7.5 [5.8 – 9.6] | 126.50 | 650 |

<sup>a</sup>Lower HIV incidence: < 3 per 1,000 uninfected adults (15-49); Higher HIV incidence: >3 per 1,000 uninfected adults (15-49). Source: Year 2024: https://aidsinfo.unaids.org/databook
<sup>b</sup> Source: Year 2023: https://data.worldbank.org/indicator/SH.XPD.GHED.PC.CD?name\_desc=false
<sup>c</sup> Cost-effectiveness thresholds are based on the lowest estimate [26, 27]

We then calculated the net health benefit (NHB) of each scenario for each country and model. NHB is the health gains expected from a policy choice, net of health opportunity costs [36]. It is calculated as incremental DALYs averted in the modeled scenario, less incremental costs divided by the CET, in comparison to the worst case scenario. Althought trends in HIV incidence across the 50-year timeframe are implicitly captured in DALY calculations, incidence we also included incidence trends in the results tables to provide additional context for interpreting the ICERs. Since the different models operate independently and could generate ICERs and NHBs that do not match for the same scenarios within the same country, we also used the model outputs to calculate the percent change in modeled HIV incidence among adults 15-49 years from 2024 to 2073 for each country by scenario and model in order to provide additional information to assist in the determination of optimal resource allocation.

We present the change in HIV incidence from 2024 through 2073, ICERs, and NHB results across countries and models. All cost results are presented in 2023 USD.

## Results

Main results from our analysis are summarized in Fig 1. The order of the ICER estimates for different scenarios was relatively stable for each model across different countries. For the same country, however, the models produced inconsistent estimates for the scenario costs, DALYs averted, and HIV incidence changes expected over the 50-year timeframe. Across all countries, the models indicated that the status quo scenario would produce the greatest number of DALYs averted. The Optima HIV model commonly generated cumulative cost estimates that were lower than those of other models; on the other hand, HIV Synthesis projected effects that are significantly different from other models (both higher and lower). For each country, the Goals model reported results with a much narrower range of costs across scenarios than the other models. Differences across models can be explained by parameter choices related to the expected impact of HIV prevention interventions and the continued availability of ART. Nevertheless, within each country, the models generally identified the same scenarios as either on the efficiency frontier or dominated.

**Fig 1.**
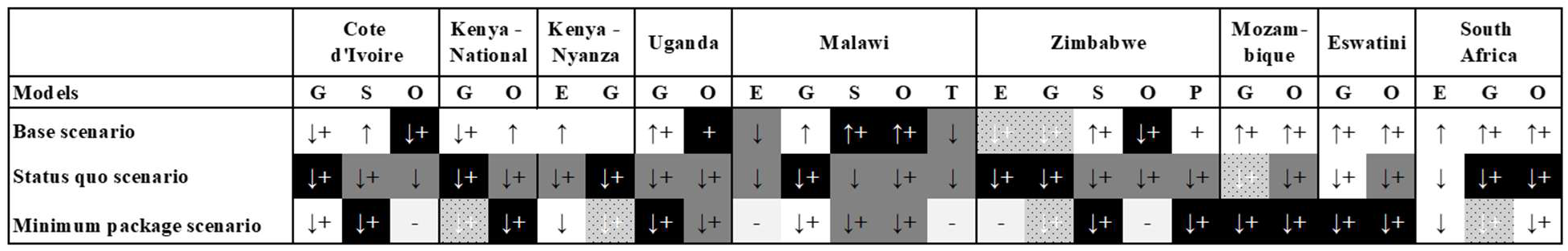
Summary of ICER, positive NHB and declining incidence results across countries, models and scenarios. Model abbreviations: E: EMOD HIV; G: Goals; S: HIV Synthesis; O: Optima HIV; P: PopART: T: Thanzi la Onse. White cells in the “Models” row indicate the models that participated in each location. The three scenario rows summarize the scenario(s) that is (are) cost-effective for each country as follows: A black square indicates the optimal cost-effective scenario relative to the country’s CET. A dark grey square indicates a scenario that is also cost-effective (i.e., on the efficiency frontier and below the country’s CET). A light grey square indicates the scenario is on the efficiency frontier but exceeds the country’s CET. A white square indicates the scenario is dominated. The symbol “↓” indicates HIV incidence is declining across the 50-year timeframe. The symbol “↑” indicates HIV incidence is increasing across the 50-year timeframe. The symbol “+” indicates the scenario has positive NHBs. The symbol “-” indicates no minimum package was identified and therefore the scenario was not modeled.

HIV incidence results are presented in S 5, and cumulative cost results and DALYs accrued are presented in S 6. Visualizations of the efficiency frontiers can be found in S 7. Table 3 illustrates the NHB for each scenario included in the models by country.

**Table 3.**
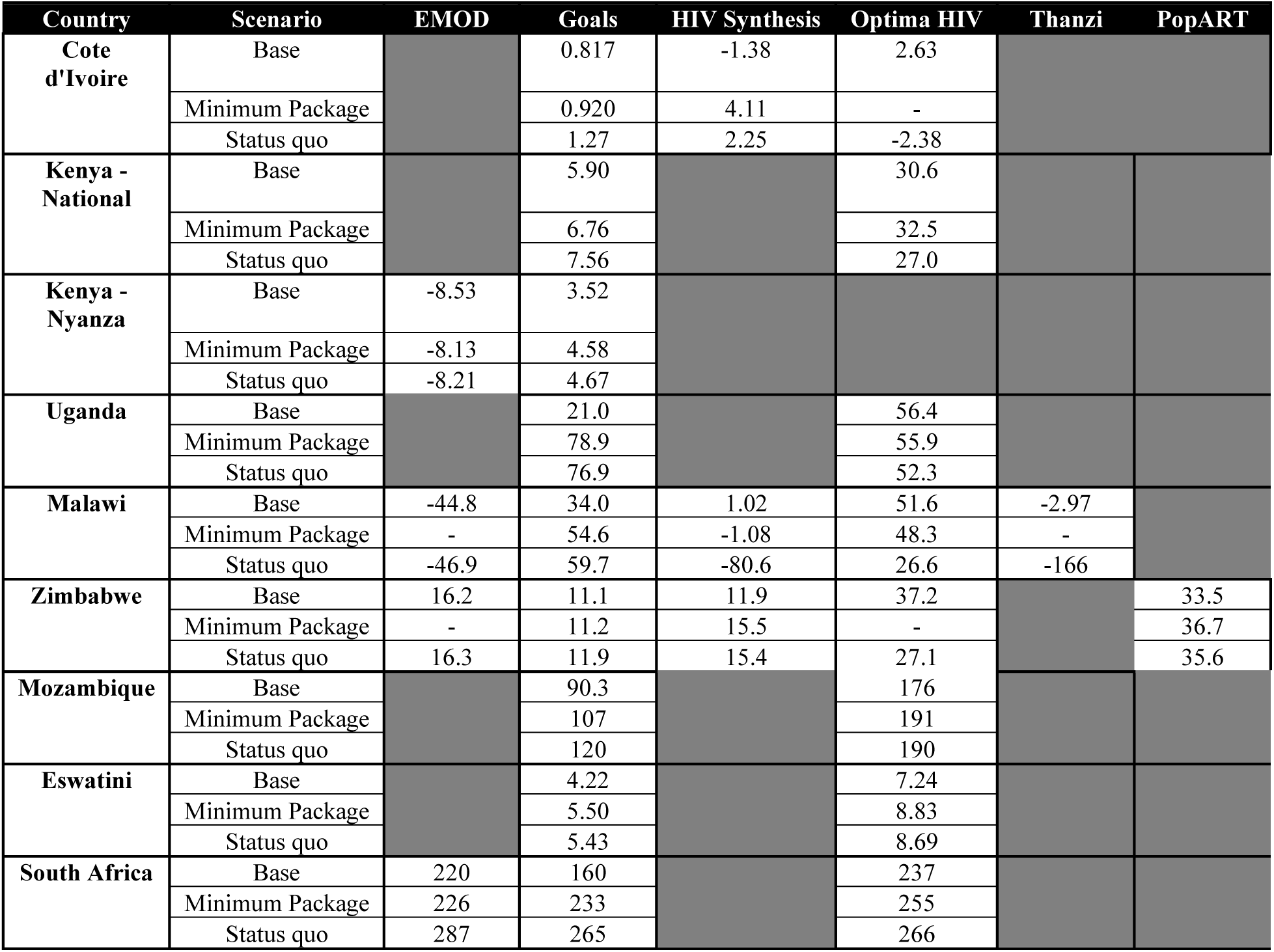
Incremental net health benefit (millions) of each scenario vs worst case scenario, by model.

| **Country** | **Scenario** | **EMOD** | **Goals** | **HIV Synthesis** | **Optima HIV** | **Thanzi** | **PopART** |
|---|---|---|---|---|---|---|---|
| **Cote d'Ivoire** | Base |  | 0.817 | -1.38 | 2.63 |  |  |
|  | Minimum Package |  | 0.920 | 4.11 | - |  |  |
|  | Status quo |  | 1.27 | 2.25 | -2.38 |  |  |
| **Kenya - National** | Base |  | 5.90 |  | 30.6 |  |  |
|  | Minimum Package |  | 6.76 |  | 32.5 |  |  |
|  | Status quo |  | 7.56 |  | 27.0 |  |  |
| **Kenya - Nyanza** | Base | -8.53 | 3.52 |  |  |  |  |
|  | Minimum Package | -8.13 | 4.58 |  |  |  |  |
|  | Status quo | -8.21 | 4.67 |  |  |  |  |
| **Uganda** | Base |  | 21.0 |  | 56.4 |  |  |
|  | Minimum Package |  | 78.9 |  | 55.9 |  |  |
|  | Status quo |  | 76.9 |  | 52.3 |  |  |
| **Malawi** | Base | -44.8 | 34.0 | 1.02 | 51.6 | -2.97 |  |
|  | Minimum Package | - | 54.6 | -1.08 | 48.3 | - |  |
|  | Status quo | -46.9 | 59.7 | -80.6 | 26.6 | -166 |  |
| **Zimbabwe** | Base | 16.2 | 11.1 | 11.9 | 37.2 |  | 33.5 |
|  | Minimum Package | - | 11.2 | 15.5 | - |  | 36.7 |
|  | Status quo | 16.3 | 11.9 | 15.4 | 27.1 |  | 35.6 |
| **Mozambique** | Base |  | 90.3 |  | 176 |  |  |
|  | Minimum Package |  | 107 |  | 191 |  |  |
|  | Status quo |  | 120 |  | 190 |  |  |
| **Eswatini** | Base |  | 4.22 |  | 7.24 |  |  |
|  | Minimum Package |  | 5.50 |  | 8.83 |  |  |
|  | Status quo |  | 5.43 |  | 8.69 |  |  |
| **South Africa** | Base | 220 | 160 |  | 237 |  |  |
|  | Minimum Package | 226 | 233 |  | 255 |  |  |
|  | Status quo | 287 | 265 |  | 266 |  |  |

### Côte d’Ivoire

With an expected CET of $255, models identified different optimal scenarios for Côte d’Ivoire’s HIV response (Table 4 a-c). According to the Goals model, the status quo scenario, which projected HIV incidence to decrease over the 50-year timeframe, dominated all other scenarios without exceeding the CET, making it the optimal cost-effective choice.

**Table 4.** ICERs calculated in each model for Côte d’Ivoire, 2024-2073.

| **4a. Goals** |  |  |  |  |  |
| *Scenario* | *HIV Incidence* | *Cumulative Costs (\$ billions)* | *DALYs Averted (millions)* | *ICER* | *Status* |
|---|---|---|---|---|---|
| Worst-case | ↓ | \$2.2 | - | - | Reference |
| Minimum Package | ↓ | \$2.4 | 1.8 | - | Dominated |
| Base | ↓ | \$2.4 | 1.7 | - | Dominated |
| Status Quo | ↓ | \$2.5 | 2.4 | 119 | On Frontier |
| **4b. Optima HIV** |  |  |  |  |  |
| *Scenario* | *HIV incidence* | *Cumulative Costs (\$ billions)* | *DALYs Averted (millions)* | *ICER* | *Status* |
| Worst-case | ↓ | \$0.4 | - | - | Reference |
| Base | ↓ | \$1.7 | 7.5 | 166 | On Frontier |
| Status Quo | ↓ | \$3.1 | 8.1 | 2,506 | On Frontier |
| **4c. HIV Synthesis** |  |  |  |  |  |
| *Scenario* | *HIV incidence* | *Cumulative Costs (\$ billions)* | *DALYs Averted (millions)* | *ICER* | *Status* |
| Worst-case | ↑ | \$1.2 | - | - | Reference |
| Minimum Package | ↓ | \$5.5 | 20.5 | 204 | On Frontier |
| Base | ↑ | \$6.0 | 17.0 | - | Dominated |
| Status Quo | ↓ | \$6.2 | 21.7 | 655 | On Frontier |

↓ decreasing; ↑ increasing; DALYs: disability-adjusted life year; ICER: incremental cost-effectiveness ratio. Note: Optima HIV did not include a Minimum Package scenario for Cote d’Ivoire.

Optima HIV’s status quo scenario projects declining HIV incidence and lies on the efficiency frontier. The negative NHB of this scenario indicates that the health gains achieved would be insufficient to offset the opportunity costs at the country’s CET. The model does not include a minimum package scenario for Côte d’Ivoire, since HIV incidence is already projected to decline in the base scenario, and no interventions are cost-saving. The base scenario is identified as the optimal strategy in terms of cost-effectiveness, suggesting that no additional interventions would provide sufficient economic benefit to justify its inclusion in a minimum package scenario.

In the HIV Synthesis model, the minimum package scenario is cost-effective at the country’s CET, suggesting that it not only maintains a declining incidence trajectory but also provides good value for money given the country’s CET. While the status quo scenario is also on the efficiency frontier and results in a decrease in HIV incidence, its ICER exceeds the country’s CET. HIV incidence is projected to increase in the worst-case and base scenarios, with the base scenario dominated.

### Kenya

At a CET of $160, the Goals model indicates that the status quo scenario is the optimal option nationally (i.e., cost-effective without exceeding the country’s CET) while the minimum package scenario is on the efficiency frontier (see Table 5 a). The minimum package scenario also had a positive NHB, indicating that its health gains outweighed the associated opportunity costs. HIV incidence is projected to decrease under all scenarios except the worst-case scenario. In the Optima HIV model, the minimum package scenario lies on the efficiency frontier with an ICER below the country’s CET, whereas the status quo scenario exceeds the CET (see Table 5 b). The minimum package scenario also has a positive NHB, supporting its cost-effectiveness at the country’s CET. The model projects declining HIV incidence in the status quo and minimum package scenarios. Both nationwide models identify the minimum package scenario as cost-effective, suggesting that it is the likely optimal strategy for national policy.

**Table 5.** ICERs calculated in each model for Kenya – National and Nyanza province, 2024-2073.

| **5a. Goals – National** |  |  |  |  |  |
| *Scenario* | *HIV Incidence* | *Cumulative Costs (\$ billions)* | *DALYs Averted (millions)* | *ICER* | *Status* |
|---|---|---|---|---|---|
| Worst-case | ↑ | \$3.7 | - | - | Reference |
| Minimum Package | ↓ | \$4.6 | 11.9 | 69 | On Frontier |
| Base | ↓ | \$4.6 | 11.6 | - | Dominated |
| Status Quo | ↓ | \$5.3 | 17.2 | 136 | On Frontier |
| **5b. Optima HIV – National** |  |  |  |  |  |
| *Scenario* | *HIV incidence* | *Cumulative Costs (\$ billions)* | *DALYs Averted (millions)* | *ICER* | *Status* |
| Worst-case | ↑ | \$3.2 | - | - | Reference |
| Base | ↑ | \$6.1 | 48.7 | - | Dominated |
| Minimum Package | ↓ | \$6.1 | 50.7 | 57 | On Frontier |
| Status Quo | ↓ | \$7.1 | 51.5 | 1,330 | On Frontier |
| **5c. Goals – Nyanza Province** |  |  |  |  |  |
| *Scenario* | *HIV incidence* | *Cumulative Costs (\$ billions)* | *DALYs Averted (millions)* | *ICER* | *Status* |
| Worst-case | ↑ | \$3.4 | - | - | Reference |
| Minimum Package | ↓ | \$4.2 | 9.2 | 80 | On Frontier |
| Base | ↓ | \$4.3 | 8.8 | - | Dominated |
| Status Quo | ↓ | \$4.4 | 10.8 | 151 | On Frontier |
| **5d. EMOD – Nyanza Province** |  |  |  |  |  |
| *Scenario* | *HIV incidence* | *Cumulative Costs (\$ billions)* | *DALYs Averted (millions)* | *ICER* | *Status* |
| Worst-case | ↑ | \$0.7 | - | - | Reference |
| Minimum Package | ↓ | \$2.9 | 5.6 | - | Dominated |
| Base | ↑ | \$2.9 | 5.2 | - | Dominated |
| Status Quo | ↓ | \$3.0 | 6.0 | 380 | On Frontier |

↓ decreasing; ↑ increasing; DALYs: disability-adjusted life year; ICER: incremental cost-effectiveness ratio.

In the Nyanza province of Kenya where HIV incidence is higher, model results diverge notably (see Table 5c-d). The Goals model again finds the minimum package and status quo scenarios to be on the efficiency frontier, with the status quo scenario being cost-effective; the model also shows HIV incidence declining under all scenarios except the worst-case scenario. In contrast, the EMOD HIV model estimates that the status quo scenario would exceed the $160 CET, and the minimum package and base scenarios are dominated. While the model projects HIV incidence to decline under the status quo and minimum package scenarios, the model’s negative NHBs for all scenarios indicate that the projected health gains would be insufficient to offset the opportunity costs at the country’s CET. Provincial policymakers will likely need to rely on additional information and national objectives to determine the appropriate set of interventions to implement.

### Uganda

The Goals and Optima HIV models differ in their preferred scenario assessment at the $120 CET. The Goals model projects declining HIV incidence under both the minimum package and status quo scenarios, with both lying on the efficiency frontier (see Table 6 a). The minimum package scenario generates the highest NHB and is cost-effective with an estimated ICER well below the CET, while the status quo ICER exceeds the CET. The base scenario is dominated, with a substantially lower NHB than either the minimum package or the status quo scenarios, and projects increasing HIV incidence.

**Table 6.** ICERs calculated in each model for Uganda, 2024-2073.

| **6a. Goals** |  |  |  |  |  |
| *Scenario* | *HIV incidence* | *Cumulative Costs (\$ billions)* | *DALYs Averted (millions)* | *ICER* | *Status* |
|---|---|---|---|---|---|
| Worst-case | ↑ | \$18.6 | - | - | Reference |
| Minimum Package | ↓ | \$20.7 | 96.2 | 22 | On Frontier |
| Status Quo | ↓ | \$21.4 | 99.8 | 188 | On Frontier |
| Base | ↑ | \$26.2 | 84.2 | - | Dominated |
| **6b. Optima HIV** |  |  |  |  |  |
| *Scenario* | *HIV incidence* | *Cumulative Costs (\$ billions)* | *DALYs Averted (millions)* | *ICER* | *Status* |
| Worst-case | ↑ | \$1.6 | - | - | Reference |
| Base | ↑ | \$4.3 | 78.4 | 34 | On Frontier |
| Minimum Package | ↓ | \$4.7 | 81.0 | 144 | On Frontier |
| Status Quo | ↓ | \$5.6 | 85.1 | 224 | On Frontier |

↓ decreasing; ↑ increasing; DALYs: disability-adjusted life year; ICER: incremental cost-effectiveness ratio.

In the Optima HIV model, the base scenario is cost-effective under the national CET of $120. However, in this scenario HIV incidence is projected to increase by 14% over the 50-year time period (see Table 6 b, S 5). The ICER for the minimum package scenario only slightly exceeds the CET, and in this scenario HIV incidence is projected to decrease by 80% over the 50-year timeframe, making this scenario an example of where donor funding for HIV programming can make a substantial difference in extending the country’s CET so that decision-makers have a clearer optimal choice (see Fig 1); we discuss this further in the Discussion section.

### Malawi

At Malawi’s CET of $80, all efficient scenarios for the EMOD and Thanzi la Onse models exceed this threshold (Table 7). Consequently, all scenarios generate negative NHB with these two models, likely reflecting the stringency of the country’s CET. The Goals model identifies the status quo scenario as cost-effective and projects a decline in HIV incidence under this scenario. Both the minimum package and base scenarios are dominated by the status quo.

**Table 7.** ICERs calculated in each model for Malawi, 2024-2073.

| **7a. Goals** |  |  |  |  |  |
| *Scenario* | *HIV incidence* | *Cumulative Costs (\$ billions)* | *DALYs Averted (millions)* | *ICER* | *Status* |
|---|---|---|---|---|---|
| Worst-case | ↑ | \$5.0 | - | - | Reference |
| Status Quo | ↓ | \$5.5 | 65.5 | 7 | On Frontier |
| Minimum Package | ↓ | \$5.6 | 62.3 | - | Dominated |
| Base | ↑ | \$6.8 | 56.3 | - | Dominated |
| **7b. Optima HIV** |  |  |  |  |  |
| *Scenario* | *HIV incidence* | *Cumulative Costs (\$ billions)* | *DALYs Averted (millions)* | *ICER* | *Status* |
| Worst-case | ↑ | \$1.1 | - | - | Reference |
| Base | ↑ | \$2.1 | 64.2 | 16 | On Frontier |
| Minimum Package | ↓ | \$2.5 | 66.5 | 196 | On Frontier |
| Status Quo | ↓ | \$4.3 | 67.6 | 1,646 | On Frontier |
| **7c. HIV Synthesis** |  |  |  |  |  |
| *Scenario* | *HIV incidence* | *Cumulative Costs (\$ billions)* | *DALYs Averted (millions)* | *ICER* | *Status* |
| Worst-case | ↑ | \$3.2 | - | - | Reference |
| Base | ↑ | \$5.2 | 25.5 | 77 | On Frontier |
| Minimum Package | ↓ | \$5.7 | 29.5 | 121 | On Frontier |
| Status Quo | ↓ | \$12.1 | 30.0 | 14,962 | On Frontier |
| **7d. EMOD** |  |  |  |  |  |
| *Scenario* | *HIV incidence* | *Cumulative Costs (\$ billions)* | *DALYs Averted (millions)* | *ICER* | *Status* |
| Worst-case | ↑ | \$1.2 | - | - | Reference |
| Base | ↓ | \$8.4 | 46.2 | 158 | On Frontier |
| Status Quo | ↓ | \$8.6 | 46.5 | 719 | On Frontier |
| **7e. Thanzi la Onse** |  |  |  |  |  |
| *Scenario* | *HIV incidence* | *Cumulative Costs (\$ billions)* | *DALYs Averted (millions)* | *ICER* | *Status* |
| Worst-case | ↓ | \$10.2 | - | - | Reference |
| Base | ↓ | \$13.7 | 40.7 | 86 | On Frontier |
| Status Quo | ↓ | \$27.2 | 46.6 | 2,297 | On Frontier |

↓ decreasing; ↑ increasing; DALYs: disability-adjusted life year; ICER: incremental cost-effectiveness ratio. Note: EMOD and Thanzi la Onse did not include a Minimum Package scenario for Malawi.

The Optima HIV and HIV Synthesis models find the base scenario to be cost-effective at the country’s CET and estimated positive NHBs; however, they also project substantial increases in HIV incidence over the 50-year horizon, by 64% and 137%, respectively. Although the minimum package and status quo scenarios lie on the efficiency frontier with both Optima HIV and HIV Synthesis models, their ICERs exceed the CET. In these scenarios HIV incidence is projected to decline over the 50-year period, with positive NHBs estimated by Optima HIV but negative NHBs estimated by HIV Synthesis. The results indicate that Malawi will likely need continued support from international funding to retain HIV control.

### Zimbabwe

Although the status quo scenario projects declining HIV incidence and lies on the efficiency frontier in all five models in Zimbabwe, its ICERs exceed the country’s CET of $275 in all but two model results (Goals and EMOD HIV), and the ICER is slightly greater than the CET in the HIV Synthesis model as well (see Table 8 a-e).

**Table 8.**
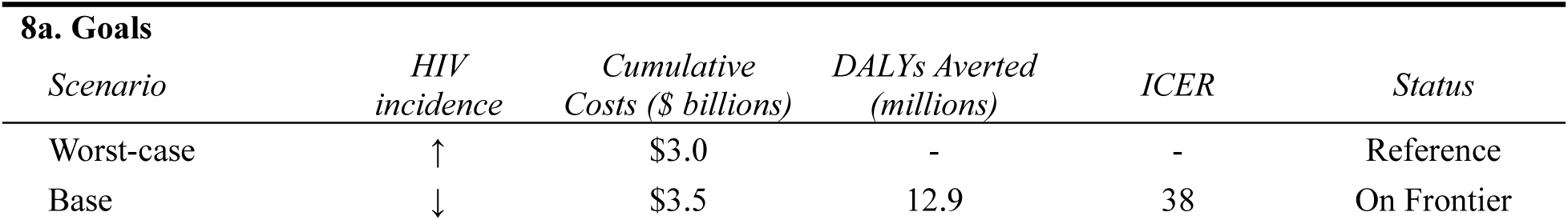
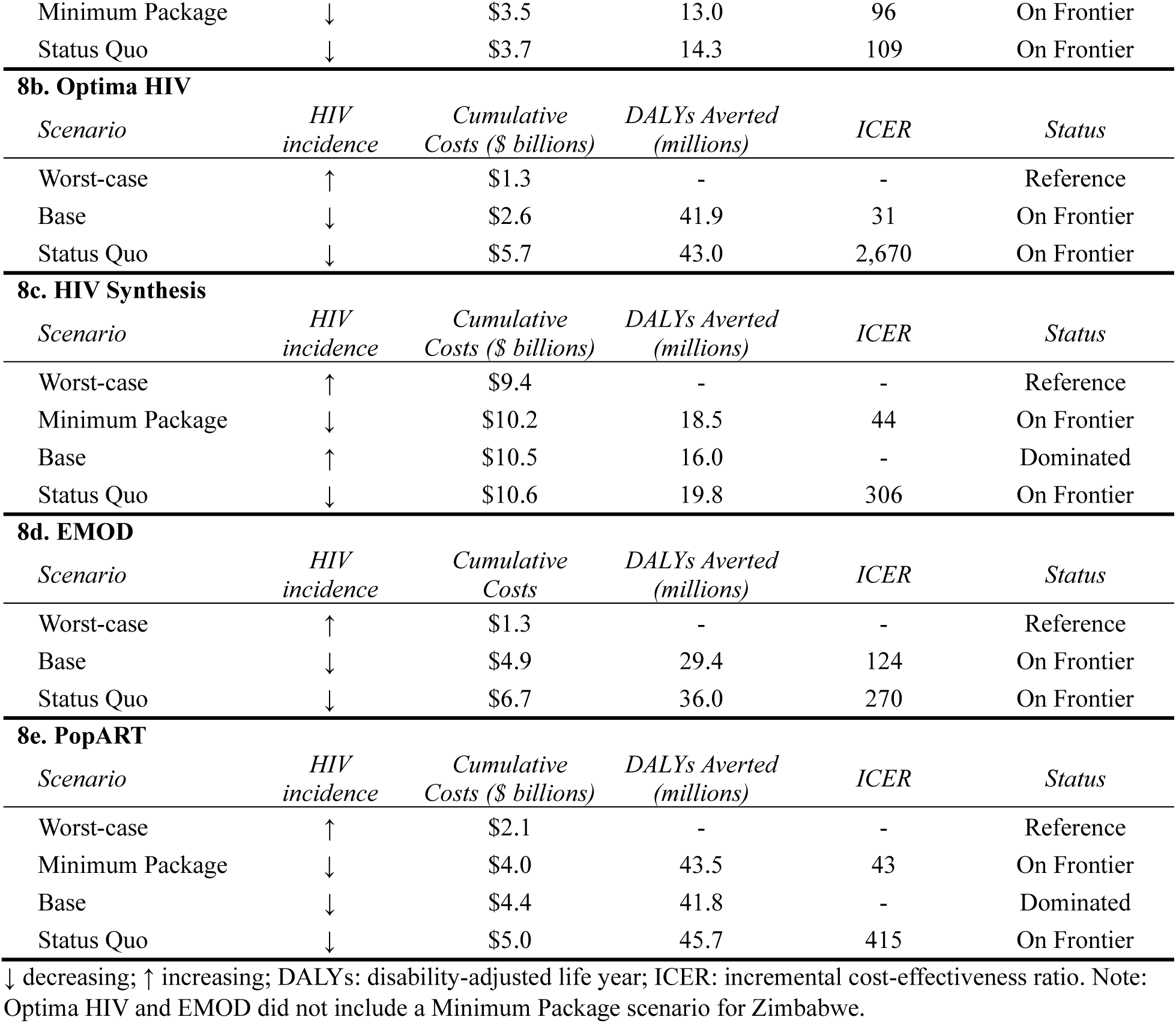
ICERs calculated in each model for Zimbabwe, 2024-2073.

The base scenario is dominated in two of the models (PopART and HIV Synthesis), with all models except HIV Synthesis projecting HIV incidence to decline under this scenario. Among the models that evaluated the minimum package scenario (i.e., Goals, HIV Synthesis and PopART), this scenario has an ICER below the CET, lies on the efficiency frontier, and is projected to reduce HIV incidence. The NHB results for all scenarios under all models are positive, indicating the models project that all scenarios would increase the overall health of the country. Consequently, policymakers in the country could reasonably prioritize the status quo, minimum package, or base scenarios depending on the CET applied or other relevant consideration such as the projected decline in HIV incidence under the minimum package scenario across models.

### Mozambique

While the status quo scenario has the highest acceptable ICER in the Goals model results, according to Optima HIV, the scenario’s ICER slightly exceeds the country’s $140 CET (see Table 9 a-b). Both models rank the minimum package and status quo scenarios as efficient, and NHB results indicate that both scenarios are cost-effective. Similarly, both models project HIV incidence would decline under those scenarios but increase under the base and worst-case scenarios. Therefore, the minimum package scenario is likely the optimal choice for policymakers in the country, especially given that its NHB according to Optima HIV is greater than that of the status quo scenario.

**Table 9.** ICERs calculated in each model for Mozambique, 2024-2073.

| **9a. Goals** |  |  |  |  |  |
| *Scenario* | *HIV incidence* | *Cumulative Costs (\$ billions)* | *DALYs Averted (millions)* | *ICER* | *Status* |
|---|---|---|---|---|---|
| Worst-case | ↑ | \$8.8 | - | - | Reference |
| Minimum Package | ↓ | \$12.5 | 134.0 | 28 | On Frontier |
| Status Quo | ↓ | \$13.1 | 150.6 | 32 | On Frontier |
| Base | ↑ | \$13.4 | 123.5 | - | Dominated |
| **9b. Optima HIV** |  |  |  |  |  |
| *Scenario* | *HIV incidence* | *Cumulative Costs (\$ billions)* | *DALYs Averted (millions)* | *ICER* | *Status* |
| Worst-case | ↑ | \$3.0 | - | - | Reference |
| Minimum Package | ↓ | \$8.7 | 231.9 | 24 | On Frontier |
| Base | ↑ | \$8.9 | 218.5 | - | Dominated |
| Status Quo | ↓ | \$11.8 | 253.0 | 149 | On Frontier |

↓ decreasing; ↑ increasing; DALYs: disability-adjusted life year; ICER: incremental cost-effectiveness ratio.

### Eswatini

At a CET of $650, the minimum package scenario, in which HIV incidence was projected to decline, is cost-effective in Eswatini according to both the Goals and Optima HIV models based on ICER and NHB calculations (see Table 10 a-b). Optima HIV estimates that the minimum package scenario would avert 99% as many DALYs as the status quo scenario would, yet costs for the status quo scenario are projected to reach approximately 10% higher over the 50-year time horizon.

**Table 10.**
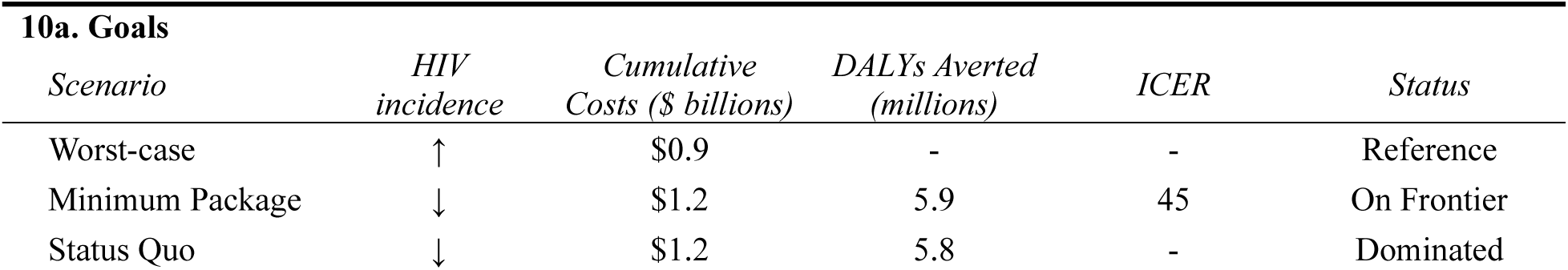
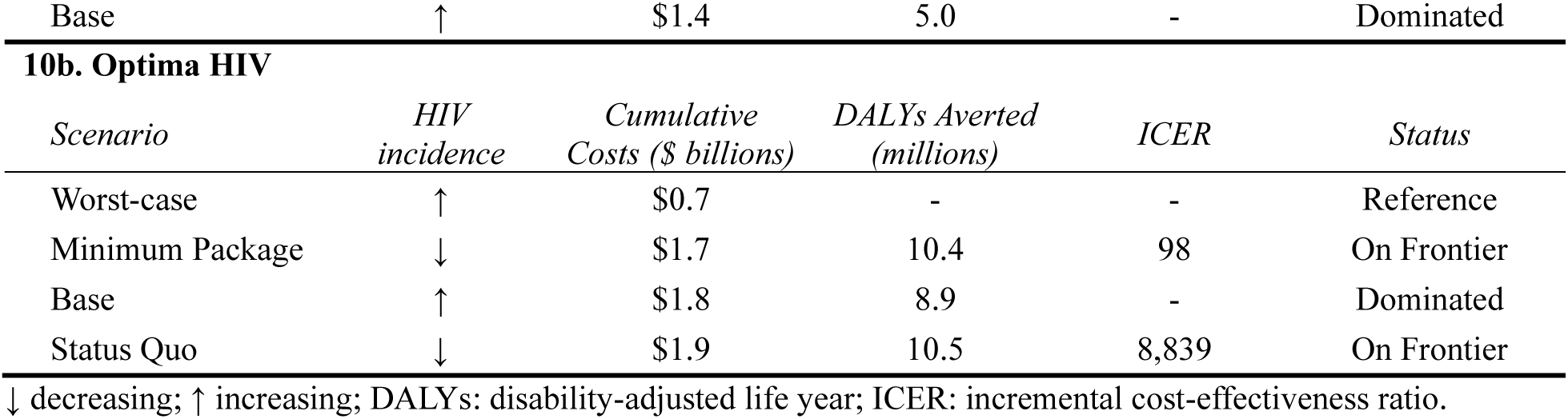
(a-b). ICERs calculated in each model for Eswatini, 2024-2073.

| **10a. Goals** |  |  |  |  |  |
| *Scenario* | *HIV incidence* | *Cumulative Costs (\$ billions)* | *DALYs Averted (millions)* | *ICER* | *Status* |
|---|---|---|---|---|---|
| Worst-case | ↑ | \$0.9 | - | - | Reference |
| Minimum Package | ↓ | \$1.2 | 5.9 | 45 | On Frontier |
| Status Quo | ↓ | \$1.2 | 5.8 | - | Dominated |
| Base | ↑ | \$1.4 | 5.0 | - | Dominated |
| **10b. Optima HIV** |  |  |  |  |  |
| *Scenario* | *HIV incidence* | *Cumulative Costs (\$ billions)* | *DALYs Averted (millions)* | *ICER* | *Status* |
| Worst-case | ↑ | \$0.7 | - | - | Reference |
| Minimum Package | ↓ | \$1.7 | 10.4 | 98 | On Frontier |
| Base | ↑ | \$1.8 | 8.9 | - | Dominated |
| Status Quo | ↓ | \$1.9 | 10.5 | 8,839 | On Frontier |

↓ decreasing; ↑ increasing; DALYs: disability-adjusted life year; ICER: incremental cost-effectiveness ratio.

### South Africa

All three models identify the status quo scenario, which is associated with declining HIV incidence, as the optimal cost-effective strategy at the CET of $1,285 (see Table 11 a-c). In Goals and EMOD, both the minimum package and status quo scenarios were on the efficiency frontier, but the status quo scenario generated greater health benefits, and it’s incremental ICER remained well below the CET. In the Optima HIV model, the status quo was the only scenario on the efficiency frontier, while the base and minimum package scenarios were dominated. These findings indicate that maintaining current levels of HIV investment would preserve a declining incidence trajectory while representing good value for money at South Africa’s CET.

**Table 11.** (a-c). ICERs calculated with each model for South Africa, 2024-2073.

| **11a. Goals** |  |  |  |  |  |
| *Scenario* | *HIV incidence* | *Cumulative Costs (\$ billions)* | *DALYs Averted (millions)* | *ICER* | *Status* |
|---|---|---|---|---|---|
| Worst-case | ↑ | \$44.4 | - | - | Reference |
| Minimum Package | ↓ | \$53.8 | 240.0 | 39 | On Frontier |
| Status Quo | ↓ | \$55.5 | 273.8 | 53 | On Frontier |
| Base | ↑ | \$69.6 | 179.3 | - | Dominated |
| **11b. Optima HIV** |  |  |  |  |  |
| *Scenario* | *HIV incidence* | *Cumulative Costs (\$ billions)* | *DALYs Averted (millions)* | *ICER* | *Status* |
| Worst-case | ↑ | \$24.7 | - | - | Reference |
| Status Quo | ↓ | \$31.4 | 271.7 | 25 | On Frontier |
| Base | ↑ | \$38.2 | 247.9 | - | Dominated |
| Minimum Package | ↓ | \$44.9 | 270.4 | - | Dominated |
| **11c. EMOD** |  |  |  |  |  |
| *Scenario* | *HIV incidence* | *Cumulative Costs (\$ billions)* | *DALYs Averted (millions)* | *ICER* | *Status* |
| Worst | ↑ | \$6.2 | - | - | Reference |
| Base | ↑ | \$46.5 | 206.0 | - | Dominated |
| Minimum Package | ↓ | \$46.6 | 211.6 | 191 | On Frontier |
| Status quo | ↓ | \$64.7 | 241.3 | 610 | On Frontier |

↓ decreasing; ↑ increasing; DALYs: disability-adjusted life year; ICER: incremental cost-effectiveness ratio.

## Discussion

The abrupt reduction of bilateral and multilateral development assistance for health around the world threatens to reverse decades of progress in addressing some of global health’s most pressing issues, including HIV prevention and treatment [37]. We conducted this cost-effectiveness analysis to complement a multi-model analysis whose aim was to identify components of minimum packages required to achieve HIV control, which we defined as HIV incidence over 50 years at least 10% lower than it was in 2023. Preventing reversals in incidence is critical, as increases in new infections could jeopardize both national and global progress toward HIV control. By evaluating the cost and health outcomes associated with these minimum packages, our study provides country decision-makers with additional evidence to inform resource allocation, and to assess how such minimum packages can be incorporated into financially constrained health program budgets.

Our analysis suggests that, in most cases, both status quo and minimum package scenarios can achieve declining HIV incidence while remaining broadly compatible with national HIV strategies and available health sector resources. Differences across models underscore the importance of considering the cost-effectiveness of scenarios alongside epidemiological outcomes, including whether the scenarios are sufficient to preserve previous HIV gains and prevent a future resurgence in incidence. A scenario may appear cost-effective yet be insufficient to sustain past gains in HIV control or prevent future increases in HIV incidence.

Conversely, scenarios associated with stronger epidemiological outcomes may exceed cost-effectiveness thresholds. The use of multiple models in each setting helps to contextualize uncertainty and strengthens the robustness of the analysis. Where ICERs and NHBs differed across models within a country, policymakers should rely on additional information and local priorities to determine the future direction of the HIV response. Our results should be interpreted as reflecting uncertainty in the projected outcomes of alternative investment choices, rather than a single definitive recommendation. For example, in Nyanza Province in Kenya, policymakers may need to rely on national guidance or criteria beyond cost-effectiveness (e.g., epidemic control, equity in the distribution of NHB and in HIV prevention and treatment outcomes) to determine investment actions for HIV programming. They might also want to work with the modeling groups from this exercise to ensure that each model is parameterized as well as possible to the local context, to see whether differences in the findings across the models can be resolved.

Regardless of the degree of concordance across model results, cost-effectiveness represents only one of many considerations that policymakers must weigh when allocating scarce health resources [38]. This is particularly important given that the cumulative costs for most scenarios evaluated in this analysis amount to billions of USD over the 50-year horizon. As a result, decisions regarding HIV investments inevitably involve balancing efficiency, affordability, epidemiological impact, equity, and broader health system priorities. For example, in Zimbabwe, only three of the five models include a minimum package scenario, which includes different interventions according to each model (S 1), while the other two models project declining incidence in the base scenario. While these three models’ ICERs for the minimum package scenario are within the country’s CET and the scenario also yields HIV incidence declines, other scenarios may appear more cost-effective. More broadly, our findings suggest that donors and governments should consider both economic and epidemiological evidence when prioritizing investments. In settings where scenarios that maintain epidemic control exceed national CETs, external funding may play a critical role in bridging the gap between what is considered affordable and what is required to sustain progress against HIV. Consequently, remaining donor resources may achieve greater long-term impact when directed toward supporting programs that preserve declines in HIV incidence and avert future resurgence, rather than focusing only on a narrower view of cost-effectiveness.

The results of the models across the eight countries demonstrate the need to avoid substantial disruptions to HIV treatment in the face of changing assistance programs. Across all models, the worst-case scenario resulted in substantial increases in DALYs, which signifies the reemergence of HIV as a major health threat. None of the models entirely reflect the insurance properties that would result from HIV epidemic control or eradication, which would likely require greater initial investments from all countries, but would result in the permanent long-term reduction in mortality and morbidity due to new HIV infections [39,40]. Given the recent reduction in global investments in HIV and health more broadly, such a funding initiative to end HIV appears unlikely. Nevertheless, global backsliding on progress made in HIV prevention, diagnosis, and treatment would yield impacts that traverse national borders and reduce the ability of any model to accurately reflect the realities of disease control in a specific country.

This analysis did not consider changes in policies or investment strategies over time. Given the 50-year analytic horizon, such changes are highly likely to occur in response to evolving epidemiological conditions, policy priorities, funding availability, and knowledge advances. In particular, countries are likely to adjust HIV program investments as circumstances change, rather than maintaining a single strategy throughout the entire projection period.

Importantly, reductions in HIV funding driven by declines in external assistance may lead to the loss of program components, infrastructure, workforce capacity, and community-based systems that are costly and time-consuming to rebuild. This has not been accounted for in the analyses and the cost-effectiveness estimates may understate the long-term value of maintaining investments in programs that require substantial sunk costs or depend on sustained implementation to remain effective [40]. This is in line with real options valuation, whereby it is to be expected that decisions to scale back investment in programs should be taken only once health authorities are confident that this will have no detrimental effects which would require a re-start in the future. Options valuation and other approaches from the finance literature, including in relation to discounting, hold promise for future applications in HIV modeling.

This study had two key limitations. First, we used CETs established between 2010-2025, which was a period of substantial investment in development assistance for health—particularly HIV programming; since 2025, many of these investments have shifted, and the ability of LMIC governments to bear the costs projected in CETs without bilateral or multilateral support is unclear [41]. It is likely that the CET for many countries has decreased as well. We attempted to address the possible uncertainty in the CETs in our interpretation of the results, but given the recent fluctuations in health financing, suitable CETs that are reflective of countries abilities to pay for health care are now highly uncertain. Second, five of our model simulations omitted the minimum package scenario because HIV incidence was already declining in the base case and no additional interventions were found to be cost-saving: Optima HIV for Cote d’Ivoire, Optima HIV for Zimbabwe, EMOD for Zimbabwe, EMOD for Malawi, and Thansi la Onse for Malawi.

This likely lowered the accuracy of ICERs for models that compared only three scenarios; however, the NHB calculations of models comparing only three scenarios are not affected, which is partly why we have included both ICERs and NHBs in the results.

In an era of unprecedented health financing uncertainty across Africa following contractions in global development assistance for health, achieving and maintaining HIV control should remain a priority objective. Country officials are now forced to make difficult choices regarding which elements of the HIV response should be protected within domestic health budgets, while also needing to commit funding to other health conditions. Without substantial increases by national governments and their partners to fill the gap in resource needs created by the drop in bilateral and multilateral donor HIV funding, nearly 1 million new HIV infections are projected to occur by 2030 across the 55 countries previously receiving investments for HIV prevention from the US Government [3]. Our analyses find that minimum packages of HIV services capable of maintaining HIV control remain cost-effective in almost all countries, although important differences exist depending upon characteristics of the HIV epidemic and countries’ health and economic context. To maintain HIV control, the lowest income African countries will require the greatest support from among the reduced HIV and health aid that continue to be available.

## Supplements

**S 1. Multi-model analysis of the minimum package to sustain HIV incidence reductions across epidemiological settings in sub-Saharan Africa**

**S 2. Updated Consolidated Health Economic Evaluation Reporting Standards (CHEERS) checklist**

**S 3. Modeled interventions and scale-up targets**

**S 4. Intervention unit costs**

**S 5. Modeled HIV incidence (15-49 years) results by scenario, model, and year with percent change**

**S 6. Cumulative costs and DALYs accrued by country, scenario and model, discounted (2024-2073)**

**S 7. Efficiency frontier graphs of the HIV intervention scenarios, by model**

## Roles of authors

**Conceptualization:** PR, MNC, JC, KK

**Methodology:** PR, JC, MNC, KK

**Modeling:** HIV Synthesis: AP, JS, LBM; Optima HIV: RMH, ALB, DTB; Thanzi la Onse: TM; Goals: RG, RE; EMOD HIV: DTC, EM, AB, MK; PopART-IBM: MP

**Data interpretation:** MNC, JC, PR, KK, AP, JS, LBM, RMH, TM, RG, RE, DTC, EM, MP, DD

**Writing – Original Draft Preparation**: MNC, JC

**Writing – Review & Editing:** MNC, JC, PR, KK, MR, RG, DD, AP, JS, LBM, RMH, ALB, DTB, TM, RE, DRC, EM, AB, MK, MP, MK

## Acknowledgments

Models used in this exercise leveraged calibration, country engagement, and model harmonization as part of the WHO Last Mile and Modelling to Inform HIV Programmes in Sub-Saharan Africa (MIHPSA) multi-model exercises.

The **Goals Model** was developed by Avenir Health with funding from UNAIDS, WHO, the Global Fund to Fight AIDS, Tuberculosis, and Malaria, and the Gates Foundation.

**PopART-IBM** was developed as part of the HPTN 071 (PopART) trial in Zambia and South Africa, and has also been applied in Rakai, Uganda and Manicaland, Zimbabwe.

The **Optima HIV** software was conceptualized and developed by the Optima Consortium for Decision Science with technical input from the World Bank.

The **HIV Synthesis** model was co-developed by Andrew Phillips, Valentina Cambiano, Loveleen Bansi-Matharu, Jenny Smith and Matthew Hickey at the Institute for Global Health, University College London.

The **Thanzi La Onse Model** is a part of the Thanzi La Onse (Health for All) Collaboration, funded by Wellcome (and formerly GCRF and UKRI).

The **EMOD HIV** model was originally developed by the Institute for Disease Modeling (IDM) with funding from the Gates Foundation. The version used in this analysis incorporates modifications and extensions developed jointly by New York University and the University of South Africa, funded by the Gates Foundation. Calibrations for Kenya were conducted by NYU Grossman School of Medicine in collaboration with the Kenya Ministry of Health, with support from the U.S. National Institutes of Health under award numbers R01MH124478, RF1MH130238, and R01AI179417.

## Data Availability

Model inputs and outputs are available in the supplemental appendix. The model software used in this exercise can be downloaded from the websites below:

***Goals model:*** https://www.avenirhealth.org/software-spectrum.php with default data included in the installation of this open-access software package and individual country files available at www.UNAIDS.org

***EMOD HIV:*** http://hivmodeling.org/model-database/emod-hiv and source code: https://github.com/EMOD-Hub/EMOD

***HIV Synthesis:*** https://doi.org/10.6084/m9.figshare.31405968

***Optima HIV:*** https://optimamodel.com/hiv/ and source code: https://github.com/optimamodel/optima

***PopART-IBM:*** https://github.com/BDI-pathogens/POPART-IBM

***Thanzi La Onse:*** https://www.tlomodel.org/ and source code: https://github.com/UCL/TLOmodel

